# “We feel invisible”: how critically ill patients and families experience hospital care in Tanzania

**DOI:** 10.64898/2026.12.14.26356012

**Authors:** Elibariki Mkumbo, Alma Damassy, Helle Mölsted Alvesson, Fadhlun Alwy Al-Beity, Tim Baker, The APPRISE Tanzania Investigators

## Abstract

**Background:** Quality critical care should respond to patient and family needs. In low-resource hospital settings, little is known about the experiences of care during critical illness. We explored the experiences of critically ill patients and relatives in Tanzania.

**Methods:** An exploratory qualitative study using semi-structured interviews in two hospitals serving communities in Dar es Salaam and Pwani Regions. 22 participants were recruited from three groups: 9 were critically ill patients; 4 were survivors recently discharged after critical illness; and 9 were patient relatives. Interviews were conducted in Swahili, audio-recorded, transcribed, translated into English, and analyzed thematically.

**Results:** Participants described experiences in five themes: (1) fear when facing life-threatening uncertainty; (2) frustration from feeling abandoned and poorly informed; (3) turning to faith for comfort and meaning; (4) acceptance of systemic limitations and low expectations of care; (5) appreciation for health workers’ kindness and effort. These were united by an overarching sense of powerlessness due to their extreme vulnerability and yet exclusion from information and inability to influence care.

**Conclusion:** Critical illness was experienced with a sense of powerlessness in Tanzania. Improving communication, information, and family involvement, alongside strengthening essential emergency and critical care, may shift care toward partnership and safety.

## Background

Critical illness is a state of ill health with vital organ dysfunction, a high risk of imminent death if care is not provided and a potential for reversibility (1). Critical care is the management of these patients to stabilize organ function, prevent deterioration, and improve survival (2). Global standards emphasize that high-quality critical care must be patient-centered, recognizing the needs, values, and preferences of patients and families as crucial for good care (2-4).

Evidence from high-income settings shows that critically ill patients and their relatives are highly vulnerable(5). Their experiences, often shaped by fear, uncertainty, and dependence on healthcare workers, affect trust, adherence to treatment, recovery, and long-term psychological well-being (4, 6, 7). Patient-centered approaches, including clear communication, respect for dignity, emotional support, and family involvement in decision-making, can improve satisfaction and outcomes (5, 8). These elements have become central to modern critical care models globally (3).

The experiences of critically ill patients and their families in low- and lower-middle income countries such as Tanzania remain poorly understood (9). In such settings, most critical care research has focused on infrastructure, mortality rates, and clinical interventions, with little attention given to the voices of patients and families (10-12). While valuable, these studies often overlook the lived experiences of patients and relatives during critical illness. As a result, models of care and care policies risk missing key concerns that directly affect patient well-being and trust (9, 12, 13). Ignoring these perspectives risks misaligned care delivery, diminishing its effectiveness (14).

To design care that meets people’s needs, it is important to understand the experiences of those affected by critical illness. This study aims to address this gap by examining the experiences of critically ill patients, survivors of critical illness, and their relatives in Tanzania. This will guide healthcare providers, hospital administrators, and policymakers in designing patient-centered interventions and improving the quality and responsiveness of critical care.

## Materials and Methods

### Study Design

We employed a qualitative exploratory study design, using semi-structured interviews with critically ill patients, survivors of critical illness, and relatives of critically ill patients. The COREQ checklist for reporting qualitative research was used (15).

### Study setting

This study took place in the communities served by the two hospitals: one district hospital and one regional referral hospital in the Dar es Salaam and Pwani regions of eastern Tanzania respectively. The facilities were purposefully selected to include primary and secondary level hospital care. Both are public hospitals serving urban/peri-urban catchments with referrals from lower-level facilities. The hospitals’ inpatients include those who had critical illness on arrival to the outpatient and emergency departments, and those who deteriorated during their admissions.

In the study hospitals, as in other facilities in Tanzania, most critically ill patients are not treated in specialized intensive care units (ICUs) or in high dependency units (HDUs). Such units are rare and they are often full (16). Instead, they are treated in general hospital wards by doctors, nurses, and clinical officers (16). Most treating staff have received little training in critical care – some have attended short courses or have learned on the job (17). Tanzanian health facilities lack clear critical care guidelines, and only 56% of essential supplies have been seen to be ready for use, causing delays in treatment (11). In most hospitals in Tanzania, mental health and emotional support for patients and their families is limited (18). Families often do not receive clear information or counseling, especially in primary and secondary level hospitals(9).

### Participants

A total of 22 participants nine patients, nine relatives and four survivors, from the two study hospitals were interviewed (see Table 1). Participants were selected from three groups: (i) patients currently hospitalized with a critical illness who had been receiving care for ≥24 hours and were well enough to be interviewed; (ii) survivors recently discharged after treatment for a critical illness; and (iii) close relatives or caregivers who had been actively involved in care of a patient or survivor who had received ≥24 hours of hospital care. To be eligible, participants needed to be older than 18 years and to live in the catchment area of a study hospital.

**Table 1:** Characteristics of participants.

| **Hospital 1** |  |  |  |
| **Participant type** | **Department** | **Gender** | **Age group (years)** |
|---|---|---|---|
| Patient | Dialysis Unit | Male | 41–45 |
| Patient | Intensive Care Unit | Male | 36–40 |
| Patient | Medical Ward | Male | 21–25 |
| Patient | Medical Ward | Female | 36–40 |
| Patient | Medical Ward | Male | 46–50 |
| Patient | Medical Ward | Female | 41–45 |
| Survivor | Emergency Department | Female | 51–55 |
| Survivor | Surgical Ward | Male | 41–45 |
| Relative | Intensive Care Unit | Male | 41–45 |
| Relative | Intensive Care Unit | Female | 26–30 |
| Relative | Intensive Care Unit | Male | 61–65 |
| Relative | Medical Ward | Female | 31–35 |
| Relative | Medical Ward | Male | 41–45 |
| Relative | Pediatric Ward | Female | 51–55 |
| Relative | Pediatric Ward | Female | 26–30 |
| Relative | Surgical Ward | Male | 31–35 |
| **Hospital 2** |  |  |  |
| **Participant type** | **Department** | **Gender** | **Age group (years)** |
| Patient | Emergency Department | Female | 31–35 |
| Patient | Maternity Ward | Female | 41–45 |
| Patient | Maternity Ward | Female | 31–35 |
| Survivor | Emergency Department | Male | 51–55 |
| Survivor | Maternity Ward | Female | 36–40 |
| Relative | Emergency Department | Male | 26–30 |

We aimed to include a wide range at least four participants per category (patients, survivors, and relatives); at least four who had had a short admission (<7 days) and a longer admission (>7 days); at least four who had been admitted to each of the specialties medicine, surgery, obstetrics, and pediatrics; and at least four who had received care in general wards and in high-dependency units/ICUs. Once all these criteria had been fulfilled, recruitment continued until thematic saturation was reached and it was judged unlikely that new insights or themes would emerge from further interviews (19).

Two strategies were used to identify the critically ill patients who themselves, or their relative, could be eligible participants. The first involved a review of hospital records from all departments by medical doctors in the research team to identify patients admitted in the past 24 hours with severely deranged vital signs (1). In the second strategy, nurses were asked to identify patients they had cared for who were critically ill, either currently or recently, after which hospital records were reviewed using the same clinical criteria. Survivors were identified from hospital records among patients previously critically ill and discharged, and were traced in the community using recorded contact details. For each eligible patient or survivor, the primary caregiver was identified and approached in-facility if present or traced in the community using the patient’s record-listed contact. Before the interviews, participants were informed about the study purpose, procedures, privacy, and their right to withdraw at any time. Written informed consent was obtained for participation and for audio recording of the interviews.

### Data collection

Data collection took place from July to October 2024 by three trained local researchers: EM (qualitative researcher) and JK and RC (medical doctors with qualitative training). Interviews were 45–60 minutes long and were conducted in Swahili in private locations in the hospital or community as chosen by the participant. Sessions were audio-recorded, transcribed verbatim, and translated into English. Field notes captured nonverbal cues and context. Transcripts were anonymized and access limited to the research team. EM cross-checked translations against notes and originals; any discrepancies were resolved through discussion before coding.

### Data analysis

The transcripts were imported into NVivo 12 qualitative data software and read multiple times by EM to support familiarization with the content. We conducted inductive thematic analysis following Braun and Clarke’s approach (20, 21) (19). Transcripts were coded openly without a predefined framework, allowing codes to emerge directly from the data. Coding focused on participants’ experiences of critical care. Data from patients, survivors, and relatives were analyzed together to develop an integrated understanding of experiences with emphasis on identifying patterns across the dataset rather than making comparisons between participant groups or hospital settings. Codes were then reviewed and grouped into broader categories based on similarities and relationships. Through an iterative process, these categories were further refined into themes that captured patterned meanings across the dataset. Themes were continuously reviewed, compared against the data, and refined to ensure internal coherence and clear distinctions between themes.

A subset of transcripts was independently coded by two researchers (EM and FA), who then met to compare and discuss their coding, resolve differences, and develop a shared understanding of coding. Coding and interpretation were treated as an iterative and reflexive process, with ongoing discussions within the research team used to question assumptions, challenge interpretations, and refine themes to remain grounded in participants’ accounts. All the team members contributed contextual insights from the field, and senior clinicians (FA, TB) provided clinical perspectives to support interpretation of the findings within the local health system context.

## Findings

### Summary of key findings

Five sub-themes emerged: (i) **fear** when facing life-threatening uncertainty ii) **frustration** from feeling abandoned and poorly informed; (iii) turning to **faith** for comfort and meaning; (iv) **acceptance** of systemic limitations and low expectations of care; and v) **appreciation** for health workers’ kindness and effort. The subthemes have a unifying theme of **powerlessness** – a lack of control over circumstances and outcomes when receiving care for critical illness.

### Fear when facing life-threatening uncertainty

Fear was commonly reported by participants due to the life-threatening nature of critical illness. Participants described being confronted with a serious and uncertain condition affecting themselves or their loved one, often accompanied by fear of suffering or death. This created feelings of helplessness, anxiety, and emotional distress.

> “*I thought I was going to die. The machines, the pain, and the silence in the ward—it was terrifying*.” (Patient, Emergency Department,)

This fear was intensified by uncertainty surrounding the condition and its progression. Participants described not fully understanding what was happening to them or their relatives, with limited explanations from healthcare workers and delays in receiving test results. This lack of information deepened their sense of fear and loss of control.

> “*When we first brought him in, his condition was very different, and every day it kept getting worse. I had even started losing hope that he would ever regain his strength*.” (Relative, Medical Ward)

### Frustration from feeling abandoned and poorly informed

Frustration was commonly expressed by patients and relatives and was closely linked to perceived breakdowns in care processes. Participants described situations where the expected care did not occur, was delayed, or was difficult to access, leading to a sense that the system was not functioning as it should. Participants described long waiting times even when their conditions felt urgent, creating distress for both patients and relatives. Some linked these delays to shortages of staff, beds, oxygen, medicines, or essential supplies, leaving them feeling that outcomes depended on more than the illness itself. Others described prolonged periods of pain or distress while waiting for attention or bed availability, and situations where relatives were asked to purchase essential items during emergencies

> “*At 3 a.m*., *I couldn*’*t breathe. The nurse said*, ‘*The doctor only comes in daylight*.’ *I had to suffer until sunrise*.” (Patient, Medical Ward)
>
> “*We were told there was no oxygen available. How can a hospital not have oxygen for emergency cases?*” (Relative, Emergency Department)

A lack of communication about the patient’s condition, procedures, or progress, despite repeatedly asking for updates caused frustration. Participants described examinations and treatments being performed without explanation, while others felt excluded from care discussions. Some described relational aspects of care, including being spoken to harshly, ignored, or treated dismissively, which further reinforced their frustration.

> “*No one told us what was happening. We had to keep asking different people just to get an update*.” (Patient, Emergency Department)
>
> “*Some nurses were kind, but others were rude and acted like we were bothering them*.” (Relative, Emergency Department)

Financial and administrative barriers added to the frustration. Participants described situations where payments were sometimes required before care was provided, including in emergencies, and when hospital processes were unclear or difficult to navigate.

> “*They delayed treatments until payment was made, even in emergencies*.” (Relative, Deceased Patient)

### Turning to faith for comfort and meaning

Participants described turning to faith when encountering critical illness. Faith provided comfort, hope, and inner strength, especially when outcomes were terrifying or unpredictable and when medical care felt insufficient, delayed, or uncertain. Many participants framed recovery as a joint process between medical treatment and divine help, and credited God when outcomes were better than expected or when medical explanations were lacking. Faith functioned as an explanation for *why* the illness was happening and why outcomes were uncertain, while medical care remained the method for *how* the illness was treated. This reliance on faith was noted both when a critically ill patient died and when they survived.

> “*I thanked God. I felt peace, knowing the doctors had done their job*.” *(Survivor, Medical Ward)*
>
> “*God is there too because you can receive treatment and still not recover. But God works through the treatment*.” (Patient, Medical Ward)

Prayer was described as a coping strategy for both emotional distress and practical struggles, including financial challenges. For some, prayer replaced frustration with calmness, offering strength to endure hardship.

> “*I prayed more than I complained. You can*’*t fight with them, but you can ask God to help you*.” (Patient, Surgical Ward)
>
> “*Every night, I prayed louder than I cried. The hospital bills were crushing, but I begged God for strength, not just healing*.” (Relative, Dialysis Section)
>
> “*The doctors said they didn*’*t understand why the treatment wasn*’*t working. All we could do was pray—God knows what they couldn*’*t figure out*.” (Relative, Dialysis Section)

### Acceptance of systemic limitations and low expectations of care

Participants described an acceptance of the quality of care, not because they were satisfied, but because they were used to systemic limitations in public hospitals and had low expectations. Short staffing, limited supplies, and long waits were described as a normal part of care, even when a patient is critically ill. Participants adjusted their expectations and focused on the treatments that were provided, because they thought alternatives were limited and critical illness placed them in a highly dependent position. Some justified poor care as a result of workload and system pressure rather than personal neglect and care was described positively when it was better than expected.

> “*All these hospitals have challenges*… *even if the care is not perfect, you accept it*.” (Relative, Medical Ward)
>
> “*If I didn*’*t have money, I wouldn*’*t get the medicines, but I accept it because it*’*s the way things are*.” (Patient, Medical Ward)

### Appreciation for health workers’ kindness and effort

Participants expressed appreciation and gratitude towards health workers for the acts of kindness, professionalism and support during critical illness. When they felt especially vulnerable, small gestures carried significant meaning, and the appreciation centered on interpersonal care from individual staff, even amid clear system constraints. Participants expressed empathy for health workers working with heavy workloads, staff shortages, and limited supplies, often distinguishing individual effort from wider system failures.

> “*We met a few angels in the hospital who really cared. They made a difference in our journey*.” (Relative, Emergency Department)
>
> “*It wasn*’*t perfect, but I*’*m alive. For that, I*’*m thankful*.” (Patient, Emergency Department)

### Overarching Theme: A sense of powerlessness when critically ill

The five subthemes of frustration, fear, faith, acceptance and appreciation when experiencing the care of critical illness have a unifying theme of **powerlessness** – a lack of control over circumstances and outcomes. As one participant noted, ‘*we felt invisible in the care process*’. The fear and frustration reflected a lack of power to influence decisions, the timing of care, or outcomes. Faith and acceptance were used to cope, providing an understandable explanation for a situation over which they had no power, and comfort that what will be will be. Appreciation also had powerlessness at its core, in two ways. Firstly, an appreciation for staff indicates an understanding that the staff themselves are powerless: the system is under-resourced, and the health workers do not have control over the difficult environment. Secondly, as previous research has shown a low quality of care for critical illness in Tanzanian hospitals (22, 23), the fact that the participants were appreciative for the care provided demonstrates a low expectation of care quality. This low expectation is due to a lack of information about what could be done, what should be done and what is not being done – and a lack of information is a lack of power.

## Discussion

In this qualitative exploratory study in Tanzania, we have found that a deep sense of powerlessness is experienced among critically ill patients receiving care in hospitals and their relatives. Powerlessness among patients and relatives has been previously reported across health care settings (24) but remains less examined in the particular setting of life-threatening critical illness, or in the region of sub-Saharan Africa (24). Our findings align with and add to evidence linking powerlessness to vulnerability, limited control, and poor information during health crises (25). Evidence from high-income settings suggest that patient autonomy and participation are stronger when care is experienced as inclusive and supportive (26). By describing how powerlessness around critical illness in Tanzanian hospitals is shaped by both systemic and everyday interactions, this study addresses an important gap and highlights implications for wellbeing, trust, accountability, and delivery of people-centered critical care (27).

The powerlessness appears to stem from several interconnected factors. First, the severity of critical illness created a state of high dependency, where patients had limited ability to act, decide, or advocate for themselves(28). Second, system constraints, staffing shortages, limited equipment, delays in care, shortage in essential supplies, as demonstrated in other work(29). made care unpredictable and compromised quality. Third, relational aspects of care reinforced disempowerment: limited communication and the tone of interactions with health care workers left patients and families feeling ignored and excluded from decisions, consistent with prior work shows that poor communication and lack of personhood can amplify vulnerability(30). Finally, participants’ acceptance of limitations and low expectations of care appeared to reduce opportunities to question or challenge care processes. In our study, participants valued the care even when essential care elements were missing or delayed, which may enable tolerance of poor care and undermine empowerment(31). Together, these conditions left patients and relatives feeling sidelined, uninformed, and unable to influence care when it mattered the most.

Powerlessness undermines patient-centered care, which depends on inclusion, respect, effective communication, and shared decision-making (32), these elements are associated with better engagement, satisfaction, and clinical outcomes (33). In critical care, powerlessness can leave patients and families feeling sidelined, encouraging passive acceptance of poor care and reducing opportunities for accountability and system learning (31). Coping strategies such as faith and acceptance may ease distress but can also normalize system gaps, allowing poor care to persist (34). This can weaken feedback and advocacy, reducing pressure for quality improvement (35). These findings suggest addressing powerlessness may contribute to more equitable and responsive critical care.

Addressing powerlessness may involve interventions at both relational and systemic levels. Relationally, strengthening communication, and ensuring respectful provider-patient-family interactions can build trust and empower patients and relatives. Systemically, accountability mechanisms and community engagement can support feedback and improve responsiveness.

The most essential emergency and critical care include 40 clinical processes that are practical and low-cost, and include communication and empowerment as core elements alongside clinical interventions (36). Future research should test relational interventions (e.g. training in compassionate care and cultural humility), and system innovations that strengthen patients and families voices, and the implementation of essential emergency and critical care.

This study has several strengths. Recruitment through hospital records and staff referral enabled access to participants with recent, direct experience of critical illness care. This pragmatic approach allowed inclusion of individuals across multiple wards and care pathways, reflecting real-world care contexts and enhancing the practical relevance of the finding. Purposive sampling was intended to include variation across participant groups (patients, survivors, relatives), hospital level, clinical areas/specialties, and care duration; and the recruitment achieved this diversity across wards and pathways of care. The multidisciplinary research team (social science and clinical backgrounds), together with ongoing reflexive discussions, strengthened interpretation. The study also had limitations. Findings are context-specific and are most transferable to similar public, low-resource hospital settings where critical illness care is often delivered under staffing and supply constraints. Secondly, the study also did not explore differences between participant groups (patients, survivors, and relatives) or between hospital settings in depth, as the analysis focused on shared experiences across the dataset. As a result, important variations between groups or contexts may not have been fully captured. Finally, interviews were conducted within a health system context where participants may have felt cautious about expressing criticism of care, despite assurances of confidentiality, which could have influenced the openness of responses.

## Conclusion

Powerlessness defined the experiences of patients, survivors, and relatives facing critical illness in Tanzanian hospitals, expressed through fear, frustration, coping through faith, an acceptance of systemic constraints and an appreciation for the efforts of health workers despite these constraints. These findings highlight areas where care experiences may be improved. Strengthening communication, and fostering inclusion of patients and families in decisions could transform experiences in resource-limited settings – empowerment may itself be a form of treatment. Implementing such changes with global priorities such as essential emergency and critical care would ensure that dignity, inclusion, and accountability are not optional extras but core elements of quality critical care and shift critical illness care from powerlessness toward partnership and safety.

## Data Availability

The qualitative data generated and/or analyzed during the current study are not publicly available due to the sensitive nature of the interviews and the risk of participant identification. The ethics approval for this study does not permit public sharing of full interview transcripts. Data may be made available upon reasonable request to the corresponding author, subject to review and approval in accordance with institutional ethical requirements and participant confidentiality protections.

## Acknowledgments

The authors also wish to express their appreciation to the administration and staff of all two hospitals for their support during the data collection process. Additionally, the authors are thankful to all the study participants for their contributions to the data collected during the study.

## Ethical approval

The study was granted ethical approval by the Tanzanian National Institute for Medical Research (NIMR/HQ/R.8a/Vol. IX/4486), Muhimbili University of Health and Allied Sciences (MUHAS-REC-08-2023).

## Authors’contributions

EM contributed to conceptualization, methodology, investigation, formal analysis, and writing of the original draft. TB contributed to methodology, formal analysis, and supervision. FAA and HA contributed to methodology and formal analysis. JK and RC contributed to investigation. Members of the APPRISE Tanzania Investigators contributed to formal analysis. All authors contributed to writing, review and editing, and approved the final version.

## Availability of data and materials

The datasets used and/or analyzed during the current study are available from the corresponding author on reasonable request

